# Maternal Viral Load, Delivery Site and HIV Positivity Rates Among HIV-Exposed Infants in Nigeria: A Multi-State PMTCT Audit 2020-2023

**DOI:** 10.64898/2026.12.26.26371508

**Authors:** Ughweroghene Kingston Omo-Emmanuel, Feyisayo Ebenezer Jegede, Timothy Nathaniel Yakubu, Omolara Emmanuel, Bashorun Adebobola, Hafsat Iyanda

## Abstract

**Background:** Despite substantial scale-up of Prevention of Mother-to-child Transmission (PMTCT) services, Nigeria account for a disproportionately high burden of paediatric HIV infections globally. Identifying the maternal and programmatic variables strongly associated with confirmed HIV positivity rates among HIV-exposed Infants (HEIs) remains essential for targeting elimination-of-vertical-transmission efforts. We analyzed a multi-partner, multi-state Nigerian HEI/Early Infant Diagnosis (EID) audit dataset to characterise correlates of confirmed infant HIV positivity rates and implications for PMTCT outcomes.

**Methods:** We conducted a retrospective analysis of 2,510 HEI records compiled by multiple implementing partners across 17 Nigerian states covering 2020–2023. HIV status was resolved through a national testing algorithm, hierarchically from Deoxyribonucleic Acid (DNA) Polymerase Chain Reaction (PCR) results, rapid HIV serology, and final programmatic outcome consistent with the national EID testing algorithm, yielding 2,055 infants with a determinate outcome. Data inspection revealed that the dataset combines (i) comprehensive testing registers from five states (Kebbi, Yobe, Borno, Zamfara and Sokoto) with large samples and very low positivity, consistent with routine population-level EID testing, and (ii) case-enriched audit records from twelve other states with small-to-moderate samples and very high positivity rates, consistent with a targeted registry of confirmed-positive infants assembled for outcome tracking. We therefore analyzed the dataset using a case-control-style framework — comparing confirmed-positive (case) and confirmed-negative (control) infants on maternal and programmatic exposures — rather than presenting pooled positivity as a population-representative mother-to-child transmission (MTCT) rate. Associations between variables of interest were tested using chi-square tests, Mann-Whitney U tests, and multivariable logistic regression, with statistical significance defined as a two-sided p-value <0.05 and 95% confidence intervals (CIs) reported.

**Results:** Of the 2,055 infants with determinate status, 1,644 (80.0%) came from the five comprehensive-register states and 411 (20.0%) from the twelve case-enriched states (Bauchi, Edo, Cross River, Akwa Ibom, Lagos, Kano, Jigawa, Niger, Kwara, Taraba, Adamawa, Bayelsa); 51.2% were female and 48.8% male; the median infant age at diagnosis was 8 months (IQR 2–18), and the median maternal age was 30 years (IQR 26–35). Overall, 313 (15.2%) were classified as positive; restricting to the subset with a directly recorded DNA PCR result (n=1,867), 7.3% were positive, and within the five comprehensive-register states specifically, only 0.7% (12/1,644) were positive. In univariable analysis, confirmed positivity was strongly associated with maternal viral load >1,000 copies/mL before delivery (43.75% vs. 7.05% among suppressed mothers; χ²=48.93, p<0.001), non-hospital delivery (19.74% vs. 7.58% for hospital delivery; χ²=54.33, p<0.001), shorter maternal ART duration before delivery (median 18.2 vs. 42.4 months; p<0.001), longer EID turnaround time (median 30 vs. 14 days; p<0.001), younger infant age at diagnosis (median 8 vs. 11 months; p=0.037), and testing pathway (rapid-serology-only or DNA-PCR-only pathways showing higher positivity than combined rapid-plus-PCR testing; p=0.007). In multivariable logistic regression (n=812), maternal viral load >1,000 copies/mL (adjusted odds ratio [aOR]=9.95, 95% CI 4.27–23.17, p<0.001; an imprecise estimate based on 66 events) and non-hospital delivery (aOR=2.66, 95% CI 1.36–5.20, p=0.004) remained independent predictors after mutual adjustment, while newly-diagnosed-in-pregnancy status did not (aOR=1.47, 95% CI 0.75–2.88, p=0.26). The delivery-site association replicated within Cross River State alone (19.7% vs. 100% positivity, p<0.001), supporting its robustness beyond between-state confounding. Infants who received dual antiretroviral prophylaxis paradoxically showed higher crude positivity than those who did not, a pattern most consistent with confounding by indication (intensified prophylaxis preferentially given to recognised higher-risk infants) rather than a harmful effect of prophylaxis itself.

**Conclusion:** Elevated maternal viral load near delivery and non-hospital delivery were the statistically significant independent correlates confirmed HIV positivity rate among HIV-exposed infants in this multi-state Nigerian audit, although the maternal viral load estimate was imprecise, consistent with the international mechanistic and epidemiological literature on vertical HIV transmission. These findings reinforce the centrality of third-trimester viral load monitoring and facility-based delivery to Nigeria’s elimination-of-mother-to-child-transmission agenda, while the dataset’s mixed ascertainment structure underscores the need for standardized, population-representative HEI surveillance to generate valid national and sub-national transmission estimates.

## Introduction

An estimated 120,000 [82,000–170,000] children aged 0–14 years acquired HIV in 2024 globally, a 62% decline from 310,000 in 2010 [1]. Paediatric treatment coverage nevertheless lags behind that of adults: only 55% of children living with HIV received antiretroviral therapy (ART) in 2024 compared with 78% of adults, leaving an estimated 620,000 children untreated, and sub-Saharan Africa accounts for 88% of children living with HIV and 83% of new child infections [2]. The prevention of mother to child transmission of HIV (PMTCT) and early infant diagnosis (EID) cascades also differ markedly between regions: in Eastern and Southern Africa, EID reached 74% of HIV-exposed infants and treatment reached 93% of pregnant women living with HIV, compared with only 31% and 56%, respectively, in West and Central Africa, the region in which Nigeria lies [2].

Nigeria carries one of the largest paediatric HIV burdens in the world. Despite a decade of scaled-up prevention of PMTCT services, the country continues to account for a disproportionate share of the world’s new child HIV infections, with an estimated 21,000 new infections among children in 2020 alone, the highest of any country globally that year [3]. Nigeria’s final (18–24-month) mother to child transmission (MTCT) rate has been estimated at approximately 10% in nationally oriented programme evaluations, well above the Joint United Nations Programme on HIV/AIDS (UNAIDS) elimination targets of <2% among non-breastfeeding and <5% among breastfeeding infant populations [3].

Evidence from facility-based studies further illustrated the persistent challenge of vertical HIV transmission in Nigeria. A retrospective study conducted at the HIV-exposed infant clinic of General Hospital Kafanchan, Kaduna State, reviewed 276 infant DNA polymerase chain reaction (PCR) results from December 2009 to December 2011 and reported an MTCT rate of 9.1% among infants whose mothers received PMTCT interventions at different stages, including during pregnancy, labour or after delivery [4]. The study included infants whose mothers had received PMTCT interventions during pregnancy as well as those identified as HIV-positive only during labour or subsequent health facility visits. This highlighted the potential consequences of late identification of maternal HIV infection and delayed initiation of PMTCT interventions. However, given the study’s retrospective design, relatively small sample size and historical programme context, the findings should be interpreted as evidence from a specific facility-based cohort rather than as a current estimate of Nigeria’s national MTCT rate.

Achieving and sustaining the UNAIDS elimination targets requires more than broad PMTCT service coverage. It also requires a precise, evidence-based understanding of the maternal, clinical and programmatic factors that contribute to residual transmission risk within routine service-delivery settings, including the timing of maternal HIV diagnosis, access to and adherence to antiretroviral therapy (ART), viral-load suppression, infant prophylaxis and feeding practices.

In Nigeria, EID is implemented through a nationally defined testing algorithm set out in the National Guidelines for HIV Prevention, Treatment and Care [5]. HIV-exposed infants (HEI) are identified through the PMTCT cascade, and the 2020 guidelines recommended HIV DNA PCR testing at birth (0–3 days of age), again at 6–8 weeks of age (or at the earliest opportunity thereafter), and six weeks after complete cessation of breastfeeding. Infants who remain well are also offered serological (rapid antibody) testing at 9 months of age, with an immediate virological test if the result is reactive, and a positive virological result should prompt immediate initiation of antiretroviral therapy while a second specimen is collected for confirmation. DNA PCR results are expected to reach the clinic and caregiver as soon as possible and within four weeks of specimen collection at the latest; specimens from facilities without PCR capacity or EID point-of care testing are moved to testing laboratories through the National Integrated Sample Referral Network, and PCR laboratories are expected to be linked through a national laboratory information management system to patient records and the national data repository [5,6].

The outcome of an HEI is established by antibody testing at 18 months of age or later (and at least six weeks after cessation of breastfeeding), with infected infants linked to treatment; programmes track the DNA PCR result, the 9-month rapid test and the programmatic final outcome for each infant [3,5]. The national guidelines also define high-risk infants as those born to women who received no antiretroviral drugs, less than four weeks of antiretroviral drugs, or who had a viral load above 1,000 copies/mL in the month before delivery [5]. These fields and definitions underpin the status-resolution algorithm and the exposure variables used in this analysis.

The biological and clinical determinants of vertical HIV transmission are well established internationally. A 2025 systematic review and meta-analysis of maternal HIV viral load (mHVL) and vertical transmission found that perinatal transmission with an mHVL below 50 copies/mL was 0.2% or less overall, and that zero transmissions were observed among women who began antiretroviral therapy (ART) before pregnancy and sustained an mHVL below 50 copies/mL near birth — supporting the applicability of the “Undetectable = Untransmittable” (U=U) principle to pregnancy and birth, though not yet conclusively to breastfeeding [7]. Even among women with a viral load below the older 500 copies/mL threshold, however, residual transmission risk persists: a case-control study nested in the French Perinatal Cohort found that viral load remained the only factor independently associated with transmission after multivariable adjustment for CD4+ count and ART timing [8], and a nested case-control study in Zimbabwe similarly found that each log10 increase in antenatal viral load was associated with a 29% increase in transmission risk [9].

Mode of delivery remains an important consideration in preventing MTCT of HIV; however, contemporary evidence and clinical guidelines emphasise mHVL near delivery, ART use and adherence rather than recommending elective caesarean section for all women living with HIV. The 2025 US National Institutes of Health (NIH) perinatal HIV guidelines recommend scheduled caesarean birth at 38 weeks’ gestation when maternal HIV RNA is above 1,000 copies/mL or unknown near delivery. Conversely, caesarean birth solely to prevent HIV transmission is not recommended for women receiving ART whose viral load is 1,000 copies/mL or lower near delivery [10]. Similarly, the 2025 British HIV Association (BHIVA) guidelines recommend individualising the mode of delivery based on the most recent maternal viral-load result, generally measured at 36 weeks’ gestation. They support planned vaginal delivery when viral load is below 50 copies/mL, recommend planned caesarean section at 50–399 copies/mL after considering viral-load trajectory, ART duration, adherence, obstetric factors and the woman’s preferences, and recommend caesarean section at viral loads of 400 copies/mL or higher [11]. These recommendations highlight the importance of timely antenatal HIV viral-load monitoring, individualised birth planning and access to skilled obstetric care. This is particularly relevant in Nigeria, where a substantial proportion of deliveries occur outside formal health facilities, potentially limiting access to viral-load-informed delivery planning and appropriate intrapartum interventions [12].

Nigeria-specific evidence was consistent with these international findings. A retrospective analysis of 1,651 mother-infant pairs across two health facilities in Adamawa State reported an overall MTCT rate of 9.7% at a median infant age of 8 weeks; declining from 14.3% in 2008 to 4.9% in 2014 as PMTCT protocols strengthened, with the lowest transmission observed when both mother and infant received antiretroviral treatment or prophylaxis [13]. Further, a larger nine-state Nigerian study of 2,405 HIV-exposed infants (HEIs) followed for 18–24 months found a final positivity rate of 2.8%, with rural maternal residence, lack of maternal ART or antiretroviral prophylaxis, mixed infant feeding, and low infant birth weight all independently correlated with a positive final outcome [3]. Importantly, facility-based samples such as these are not population-representative [3], underscoring a broader methodological challenge in Nigerian PMTCT/EID research: routinely compiled, multi-partner audit datasets — often the most readily available source of programmatic HEI data — are frequently assembled for case-tracking or quality-audit purposes rather than population surveillance, and therefore require careful, transparent handling to avoid misinterpreting case-enriched samples as representative transmission-rate estimates.

The Nigerian government has articulated milestones and targets for the elimination of mother-to-child transmission (EMTCT) of HIV: the EMTCT initiative was launched in 2015 and has since strengthened national ownership of the PMTCT programme [12]. Programmatic data showed that Nigeria accounts for roughly one-third of all MTCT globally, and the National Agency for the Control of AIDS (NACA) has identified inconsistent antenatal care attendance and facility delivery as key threats to the EMTCT milestones and targets [12]. Understanding which maternal and health-system factors most strongly predict confirmed infant HIV positivity rate — and doing so with appropriate methodological transparency about how such audit data are assembled — is therefore directly relevant to national and state-level EMTCT strategy.

This study analyzed a multi-partner, multi-state Nigerian HEI/EID audit dataset covering 17 states to examine the association between confirmed infant HIV positivity and a comprehensive set of maternal, infant, and programmatic factors: mHVL before delivery, maternal ART status before pregnancy, delivery site, infant antiretroviral prophylaxis, EID turnaround time (TAT), infant sex, maternal age, maternal ART duration, estimated gestational age at maternal diagnosis, maternal ART regimen, clinical intervention for maternal viraemia, infant age at diagnosis, and infant testing pathway (rapid serology, DNA PCR, or both), alongside descriptive positivity patterns by facility, local government area (LGA), and state. Our objective was to identify the maternal and programmatic correlates of confirmed HIV positivity among HIV-exposed infants in Nigeria.

## Materials and Methods

### Study Design and Data Source

We conducted a retrospective analysis of a de-identified, multi-partner audit dataset of HEIs and their mothers. The dataset was extracted and assembled by implementing partners for programmatic case tracking and a reverse audit of HEI HIV positivity (tracing back from confirmed-positive infants to maternal and programmatic factors). It contained records from 166 health facilities in 135 local government areas (LGAs) across 17 Nigerian states. No private facilities were included.

### Dataset and Period

The dataset contained 2,510 mother–infant pairs with testing and tracking dates from 2020 to 2023. Each record represents one mother–infant pair. It contains a total of 30 variables covering maternal HIV diagnosis and treatment history, delivery circumstances, infant testing and prophylaxis, and final clinical outcome.

### Rationale for the Selected States

The states were not selected by sampling design. They are the states contributing to implementing partners (Accelerating Control of the Epidemic (ACE) 1–6, Reaching Impact, Saturation and Epidemic Control (RISE), and Key Population Community HIV Services Action and Response (KP CARE) 1) supported PMTCT and EID services with funding from the then United States Agency for International Development (USAID), and from which records were submitted to the programme audit. Findings therefore describe the audited facilities and should not be generalised to all facilities in these states or to Nigeria as a whole.

### A Critical Data-Structure Finding: Differential Case Ascertainment

During data cleaning, we identified a structural feature of the dataset with direct implications for its analysis and interpretation. Five states (Kebbi, Yobe, Borno, Zamfara, Sokoto; combined n = 1,644 infants with determinate status) showed large sample sizes and a very low proportion of confirmed-positive outcomes (0.7%, 12/1,644), a pattern consistent with comprehensive, population-level EID testing registers in which the great majority of tested infants are, as epidemiologically expected, HIV-negative. In contrast, the remaining twelve states (Bauchi, Edo, Cross River, Akwa Ibom, Lagos, Kano, Jigawa, Niger, Kwara, Taraba, Adamawa, Bayelsa; combined n = 411 infants with determinate status) showed small-to-moderate sample sizes and a very high proportion of confirmed-positive outcomes (73.2%, 301/411), including several states in which effectively all determinate-outcome infants were positive (e.g., Kano, 24/24; Edo, 16/16; Bauchi, 7/7).

This bimodal pattern — an extreme, state-level split between near-zero and near-universal positivity, occurring even among infants whose status was resolved directly from a recorded DNA PCR result rather than only from the programmatic final-outcome field — is not biologically plausible as a true reflection of underlying transmission rates, and is consistent instead with the dataset’s evident origin as a partner-compiled “positive audit” (as reflected in the source filename), in which certain partners appear to have contributed curated registries of already-identified HIV-positive infants for outcome and care-linkage tracking, while others contributed comprehensive testing line-lists inclusive of the full negative-predominant denominator.

This structural feature means that pooled, dataset-wide HEI positivity in this analysis cannot be interpreted as a population-representative estimate of mother-to-child transmission (MTCT) in the source states. We adopted this case-control framing throughout the present analysis, treating confirmed-positive infants as cases and confirmed-negative infants as controls, and we additionally conducted a within-state robustness check (see Statistical Analysis) to assess whether key associations held independent of the between-state ascertainment difference.

### Outcome Variable: HEI HIV Status

HEI HIV status was resolved using a pre-specified hierarchical algorithm applied to three source fields:

1. The DNA PCR result field (the virological gold standard),
2. The programmatic “Final Outcome” field (in which “Linked to Treatment”, “Enrolled on ART”, and “Stopped Treatment” were coded as positive, given that only confirmed HIV-positive infants would be linked to antiretroviral care), and
3. The HIV rapid serology result at 9 months (a screening test requiring confirmatory virological testing, used only as a last-resort fallback). For each infant, the first available, resolvable (Positive/Negative) result was taken in this priority order. Among 1,122 infants with both a resolvable DNA PCR result and a resolvable Final Outcome, concordance was 98.4%, supporting the validity of this hierarchical approach. Free-text entries indicating a pending, awaiting, or repeat result, or containing a date value (identified as a likely data-entry artefact) rather than a result, were treated as unresolved. Using this algorithm, 2,055 of 2,510 infants (81.9%) had a determinate HIV status (313 positive, 1,742 negative) and constituted the analytic sample; the remaining 455 infants (18.1%) had no resolvable result across all three fields and were excluded from outcome analyses.

### Exposure Variables

Maternal, infant, and programmatic characteristics were extracted, cleaned, standardized, and analyzed as potential determinants of infant HIV infection. The exposure variables were defined and operationalized as follows:

#### Maternal HIV viral load before delivery

Maternal HIV viral load measurements were extracted from free-text entries, converted into continuous numerical values expressed as copies/mL, and subsequently categorized as <1,000 or ≥1,000 copies/mL, consistent with the established clinical threshold for elevated HIV viraemia.

#### Maternal antiretroviral therapy status before pregnancy

Maternal ART status at conception was inferred from the variable indicating whether HIV diagnosis occurred during the index pregnancy. Mothers newly diagnosed during pregnancy were classified as presumed ART-naïve at conception, whereas those with a previously established HIV diagnosis were classified as potentially receiving ART before conception. This variable was treated as a proxy for pre-pregnancy ART exposure rather than a direct measure of treatment initiation or adherence.

#### Place of delivery

Delivery locations were categorized as hospital-based or non-hospital deliveries, with the latter comprising home births and deliveries occurring outside formal healthcare facilities.

#### Infant antiretroviral prophylaxis

Infant prophylaxis was classified as dual or combination antiretroviral prophylaxis, nevirapine (NVP) monotherapy, or no prophylaxis recorded, based on information documented in the infant prophylaxis fields. Because the dataset did not consistently capture the timing of prophylaxis initiation relative to the WHO-recommended 72-hour postnatal window, the analysis focused on prophylaxis receipt and regimen type rather than initiation timing.

#### Early infant diagnosis turnaround time

EID turnaround time (TAT) was standardized to days by converting free-text entries expressed in different time units, including weeks and months. Records containing ambiguous or uninterpretable time units were classified as missing.

#### Maternal and infant demographic and clinical characteristics

Infant sex, maternal age at assessment (years), estimated gestational age (EGA) at maternal HIV diagnosis (weeks), and infant age at HIV diagnosis (months) were extracted and standardized. Implausible observations, including maternal ages outside 12–60 years and gestational ages outside 4–42 weeks, were excluded from the respective variable-specific analyses.

#### Duration of maternal ART before delivery

Maternal ART exposure duration was estimated by deriving the infant’s approximate date of birth from the recorded infant HIV diagnosis date and age at first contact. The interval between maternal ART initiation and the estimated delivery date was subsequently calculated. Negative durations and values exceeding 10 years were considered implausible and excluded.

#### Maternal ART regimen

Documented maternal antiretroviral regimens were standardized and categorized as first-line tenofovir/lamivudine/dolutegravir (TLD)-based therapy or second-line protease inhibitor-based therapy.

#### Clinical interventions for elevated maternal viraemia

Among mothers with documented HIV viral loads >1,000 copies/mL, clinical management was categorized according to whether an intervention, such as enhanced adherence counselling or ART regimen review, was recorded. Records without documented interventions were classified as having no intervention recorded.

#### Infant HIV testing pathway

Testing approaches were classified into three categories: combined rapid HIV serology and HIV DNA polymerase chain reaction (PCR), HIV DNA PCR alone, or rapid HIV serology alone. Classification was based on the availability of corresponding test results in the dataset.

#### Geographic characteristics

Health facility, local government area (LGA), and state identifiers were harmonized through systematic correction of spelling variations, capitalization differences, and inconsistent formatting to support geographic stratification and comparative analyses.

## Data Management, Confidentiality, and Privacy

The study utilized a secondary dataset provided by the collaborating implementing partners in de-identified form. All direct personal identifiers, including names, residential addresses, telephone numbers, and other information capable of directly identifying mothers or infants, had been removed before data transfer. Data cleaning, validation, and analysis were conducted using password-protected computers with access restricted to authorized members of the research team. No attempts were made to re-identify individual participants or link records to external identifiable databases.

To preserve confidentiality and minimize the risk of indirect identification, study findings were presented exclusively in aggregate form. Geographic categories with very small sample sizes, including Jigawa and Kwara States (each contributing fewer than five observations), were combined with other appropriate categories where necessary. Access to and further dissemination of the underlying dataset remain subject to authorization by the data-compiling implementing partners, as detailed in the Declarations section.

## Statistical Analysis

Data were processed and analyzed in Python (version 3.12.3) using the pandas (3.0.6), NumPy (2.5.4), and SciPy (1.18.1) libraries. Descriptive analyses were conducted to summarize maternal, infant, clinical, and programmatic characteristics. Categorical variables were summarized using frequencies and percentages, while continuous variables were characterized using appropriate measures of central tendency and dispersion, taking their underlying distributions into consideration.

Bivariable analyses were performed to examine associations between potential exposure variables and confirmed infant HIV infection status. Pearson’s chi-square test of independence was used to compare categorical exposures between HIV-positive and HIV-negative infants. Continuous variables, including maternal HIV viral load, EID turnaround time, and maternal ART duration, were compared using the nonparametric Mann–Whitney U test because of their right-skewed distributions.

A multivariable binary logistic regression model was fitted using the iteratively reweighted least squares estimation procedure to identify independent associations with confirmed infant HIV infection. Three clinically established exposure variables with comparatively complete data and prominent bivariable associations—maternal HIV viral load category, place of delivery, and maternal ART status before pregnancy—were included in the model. The analysis was restricted to complete cases with available information on all three explanatory variables (n = 812). Associations were expressed as adjusted odds ratios (AORs) with corresponding 95% confidence intervals (CIs).

To evaluate the robustness of associations identified in the pooled multistate analysis and account for potential differences in case ascertainment across geographic locations, a state-specific sensitivity analysis was conducted using data from Cross River State. Cross River was selected because it had a relatively substantial sample size (n = 112) and a mixed infant HIV positivity distribution (47.3%), unlike states characterized by near-zero or near-universal positivity. The principal bivariable associations involving maternal viral load, delivery location, and pre-pregnancy ART status were reassessed within this state to determine whether the observed relationships persisted within a more geographically homogeneous population, thereby reducing the potential influence of between-state differences in case ascertainment.

Given the relatively small number of confirmed HIV-positive outcomes (66 events) in the multivariable analytical sample, particular attention was paid to the precision and stability of regression estimates, as reflected by the widths of their 95% CIs. An additional sensitivity analysis using Firth’s penalized logistic regression was performed to mitigate potential small-sample and sparse-data bias. In this analysis, maternal HIV viral load was additionally modelled as a continuous log₁₀-transformed variable to assess the robustness of the observed association to alternative exposure specifications.

All statistical tests were two-sided, with a significance threshold of α = 0.05. Effect estimates were reported with 95% CIs, and findings were interpreted cautiously in consideration of the observational study design, potential residual confounding, incomplete exposure ascertainment, and variability in case ascertainment across participating states.

## Ethical Considerations

This analysis used a de-identified, aggregate programmatic audit dataset compiled by implementing partners for routine case-tracking and quality-improvement purposes; no direct patient identifiers were used in analysis. Although secondary analysis of routinely collected, de-identified programmatic data with no direct patient contact is customarily regarded as public health surveillance or quality-improvement activity that is exempt from full human-subjects review, administrative approval for the use of these data for research and publication was obtained from the Nigeria National AIDS, Viral Hepatitis and STIs Control Programme (NASCP)

## Results

### Cohort Characteristics and Outcome Resolution

The dataset comprised 2,510 HEI records from 166 health facilities, 135 LGAs, and 17 states. Applying the national hierarchical HIV-status resolution algorithm, 2,055 infants (81.9%) had a determinate outcome (313 positive, 1,742 negative) and formed the analytic sample; the remaining 455 (18.1%) had no resolvable result and were excluded from outcome analyses. Infant sex was similarly distributed (51.2% female, 48.8% male). The median maternal age was 30 years (IQR 26–35). Median infant age at diagnosis was 8 months (IQR 2–18), and median estimated gestational age at maternal HIV diagnosis was 25 weeks (IQR 20–30). Two-thirds of deliveries (64.95%) occurred outside a health facility. Most mothers (76.89%) were already known HIV-positive before the index pregnancy, and virtually all documented maternal ART regimens (99.71%) were first-line TDF/3TC/DTG (TLD). Median EID turnaround time was 14 days (IQR 14–30), and the majority of infants (66.93%) were tested by DNA PCR only, without a preceding rapid serology test (Table 1).

**Table 1.** Cohort characteristics, HEI/EID audit dataset (N = 2,510)

| **Characteristic** | **Category / statistic** | **Value** |
|---|---|---|
| Determinate HIV status resolved | n (%) | 2,055 (81.9%) |
| Infant sex | Female | 51.18% |
| Infant sex | Male | 48.82% |
| Maternal age (years) | Median (IQR) | 30 (26–35) |
| Infant age at diagnosis (months) | Median (IQR) | 8 (2–18) |
| EGA at maternal diagnosis (weeks) | Median (IQR) | 25 (20–30) |
| Maternal ART duration before delivery (months) | Median (IQR) | 39.8 (17.6–66.2) |
| EID turnaround time (days) | Median (IQR) | 14 (14–30) |
| Delivery site | Non-hospital | 64.95% |
| Delivery site | Hospital | 35.05% |
| Maternal ART status prior to pregnancy | Known HIV-positive prior to pregnancy | 76.89% |
| Maternal ART status prior to pregnancy | Newly diagnosed in pregnancy | 23.11% |
| Maternal ART regimen | TDF/3TC/DTG (TLD) | 99.71% |
| Maternal ART regimen | Second-line (PI-based) | 0.29% |
| Infant prophylaxis | None recorded | 70.45% |
| Infant prophylaxis | Dual/combination | 24.75% |
| Infant prophylaxis | NVP monotherapy only | 4.80% |
| Infant testing pathway | DNA PCR only | 66.93% |
| Infant testing pathway | Rapid serology + DNA PCR | 32.65% |
| Infant testing pathway | Rapid serology only | 0.42% |

*Note. Percentages are calculated among non-missing values for each variable; denominators therefore vary across rows owing to differential field completeness in the source audit dataset.*

### HEI Positivity by State, LGA, and Facility

Positivity varied enormously and bimodally by state (Figure 1). Five states — Kebbi, Yobe, Borno, Zamfara, and Sokoto — together contributed 1,644 of 2,055 determinate-outcome infants (80.0% of the analytic sample) with a combined positivity of only 0.73% (12/1,644), consistent with comprehensive testing registers reflecting the genuinely low background HIV prevalence documented in Nigeria’s North-West and North-East zones. The remaining twelve states, together contributing 411 infants (20.0%), showed a combined positivity of 73.24% (301/411), consistent with case-enriched audit records. Cross River State was the sole exception to this bimodal pattern, with a substantial sample (n = 112) and a genuinely intermediate positivity rate (47.3%), suggesting a more balanced, less positivity-selected ascertainment at this site (Table 2).

**Figure 1.**
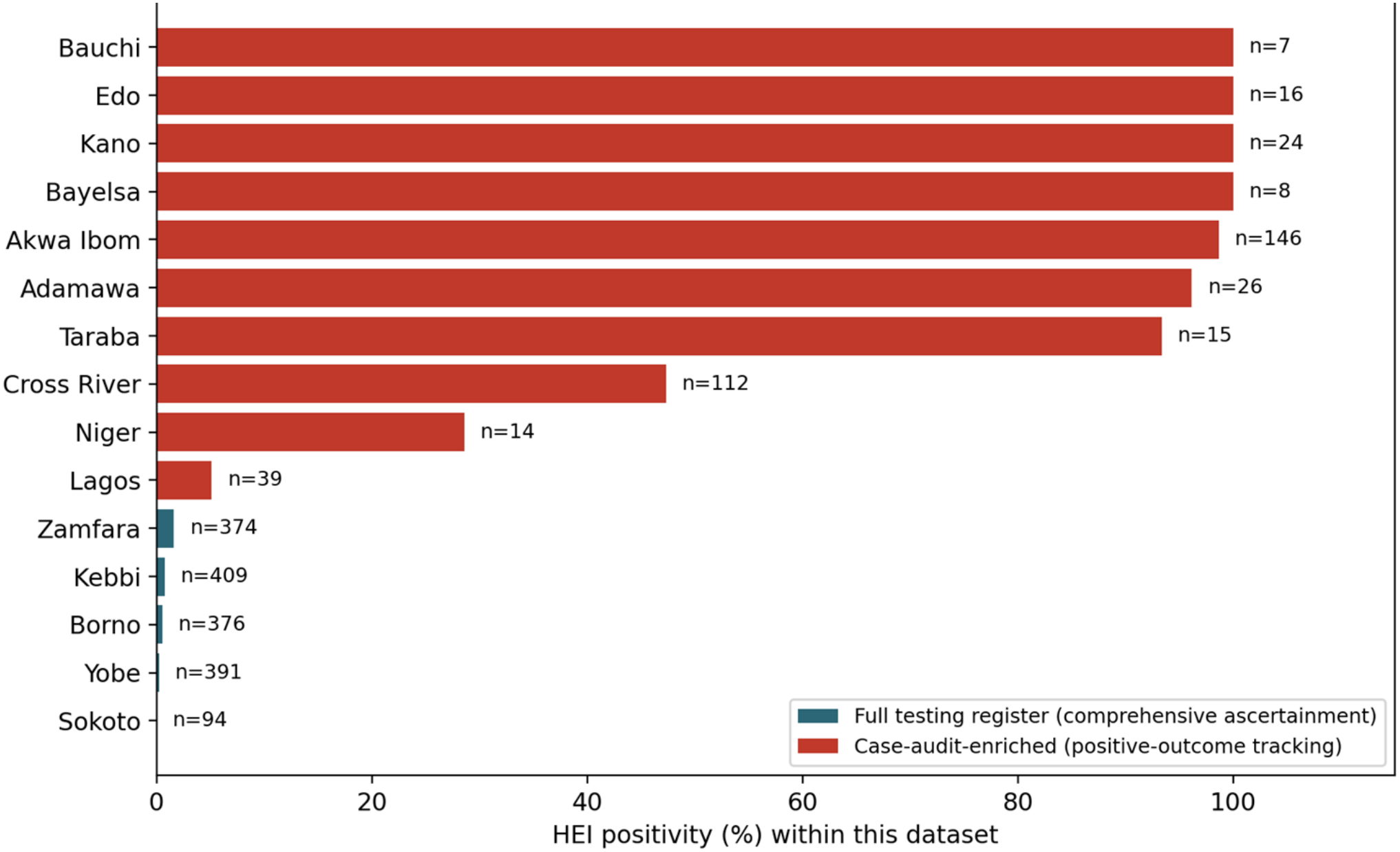
HEI HIV positivity (%) by state, HEI/EID audit dataset (states with n≥5 shown). Teal bars: states classified as full testing registers; red bars: states classified as case-audit-enriched. The stark bimodal separation between near-zero and near-universal positivity, unlikely to reflect true population-level transmission-rate differences of this magnitude, is the empirical basis for this study’s case-control analytic framing (see Methods).

**Table 2.** HEI HIV positivity by state and data-ascertainment type, HEI/EID audit dataset.

| **State** | **Ascertainment type** | **n (determinate outcome)** | **Positive (n)** | **Positivity rate (%)** |
|---|---|---|---|---|
| Kebbi | Full testing register | 409 | 3 | 0.73% |
| Yobe | Full testing register | 391 | 1 | 0.26% |
| Borno | Full testing register | 376 | 2 | 0.53% |
| Zamfara | Full testing register | 374 | 6 | 1.60% |
| Sokoto | Full testing register | 94 | 0 | 0.00% |
| Cross River | Mixed / intermediate | 112 | 53 | 47.32% |
| Akwa Ibom | Case-audit-enriched | 146 | 144 | 98.63% |
| Adamawa | Case-audit-enriched | 26 | 25 | 96.15% |
| Lagos | Case-audit-enriched (low n) | 39 | 2 | 5.13% |
| Kano | Case-audit-enriched | 24 | 24 | 100.00% |
| Niger | Case-audit-enriched (low n) | 14 | 4 | 28.57% |
| Edo | Case-audit-enriched | 16 | 16 | 100.00% |
| Taraba | Case-audit-enriched | 15 | 14 | 93.33% |
| Bayelsa | Case-audit-enriched | 8 | 8 | 100.00% |
| Bauchi | Case-audit-enriched | 7 | 7 | 100.00% |
| Jigawa, Kwara | Case-audit-enriched (n<5 each) | 4 | 4 | 100.00% |

*Note. “Full testing register” states: large samples with positivity consistent with comprehensive EID testing coverage. “Case-audit-enriched” states: smaller samples with positivity far exceeding any plausible population transmission rate, consistent with curated registries of confirmed-positive infants. Cross River State's intermediate, substantial-n profile suggests more balanced ascertainment; it was used for the within-state robustness check reported below. Rates should not be compared across ascertainment categories as measures of relative transmission risk.*

### Univariable Associations with Confirmed HEI HIV Positivity: Categorical Exposures

Table 3 summarized the univariable associations between confirmed HEI HIV positivity and each categorical exposure variable. Maternal viral load >1,000 copies/mL before delivery was associated with more than a six-fold higher positivity than viral suppression (43.75% vs. 7.05%; χ2 = 48.93, p < 0.001). Non-hospital delivery was associated with more than double the positivity of hospital delivery (19.74% vs. 7.58%; χ2 = 54.33, p < 0.001). Infants of mothers already known HIV-positive prior to the index pregnancy showed higher positivity than infants of mothers newly diagnosed during pregnancy (16.86% vs. 8.18%; χ2 = 21.97, p < 0.001), a counter-intuitive direction discussed further below. No documented clinical intervention for maternal viraemia >1,000 copies/mL was associated with more than double the positivity of documented intervention (25.34% vs. 11.93%; χ2 = 6.30, p = 0.012). Testing pathway was significantly associated with positivity (χ2 = 9.93, p = 0.007): infants tested by rapid serology only had the highest positivity (28.57%, though based on a very small n = 7), followed by DNA PCR only (8.50%), with the lowest positivity among infants who received both rapid serology and DNA PCR testing (5.46%). Maternal ART duration category was strongly associated with positivity (χ2 = 35.74, p < 0.001), with the lowest positivity among infants whose mothers had been on ART for more than 9 months before delivery (8.27%) and higher positivity among those started closer to delivery. Infant sex and maternal ART regimen (first-line TLD vs. second-line) were not significantly associated with positivity.

**Table 3.** Univariable associations between categorical exposures and confirmed HEI HIV positivity.

| **Exposure** | **Category** | **n** | **Positivity rate (%)** | **χ²** | **p-value** |
|---|---|---|---|---|---|
| Maternal VL before delivery | ≤1,000 copies/mL | 802 | 7.05% | 48.93 | <0.001 |
|  | ≥>1,000 copies/mL |  | >1,000: 43.75% |  |  |
| Delivery site | Hospital | 2,019 | 7.58% | 54.33 | <0.001 |
|  | Non-hospital |  | 19.74% |  |  |
| Maternal ART status prior to pregnancy | Known prior to pregnancy | 2,037 | 16.86% | 21.97 | <0.001 |
|  | Newly diagnosed in pregnancy |  | 8.18% |  |  |
| Intervention for maternal VL>1,000 | Intervention given | 255 | 11.93% | 6.30 | 0.012 |
|  | No intervention recorded |  | 25.34% |  |  |
| Testing pathway | Rapid + DNA PCR | 1,877 | 5.46% | 9.93 | 0.007 |
|  | DNA PCR only |  | 8.50% |  |  |
|  | Rapid serology only |  | 28.57%* |  |  |
| Maternal ART duration category | <2 weeks | 1,043 | 27.27% | 35.74 | <0.001 |
|  | 2 weeks–3 months |  | 32.08% |  |  |
|  | 3–9 months |  | 12.50% |  |  |
|  | >9 months |  | 8.27% |  |  |
| Infant prophylaxis | No prophylaxis | 628 | 38.36% | 46.40 | <0.001 |
|  | NVP monotherapy only |  | 3.85%* |  |  |
|  | Dual/combination |  | 64.49%† |  |  |
| Infant sex | Female | 2,052 | 15.68% | 0.23 | 0.629 |
|  | Male |  | 14.82% |  |  |
| Maternal ART regimen | TDF/3TC/DTG (TLD) | 1,980 | 13.33% | 0.39 | 0.531 |
|  | Second-line (PI-based) |  | 28.57%* |  |  |

*\* Based on a small subgroup (n < 10); interpret with caution. † Counter-intuitive direction attributed to confounding by indication (see Discussion), not interpreted as a harmful prophylaxis effect.*

Infant antiretroviral prophylaxis showed a statistically significant but counter-intuitive association: infants who received dual/combination prophylaxis had markedly higher positivity (64.49%) than those with no prophylaxis recorded (38.36%) or Nevirapine (NVP) monotherapy only (3.85%; χ2 = 46.40, p < 0.001). As discussed below, this pattern is judged most consistent with confounding by indication — dual prophylaxis being preferentially initiated or intensified for infants already recognized as higher-risk (e.g., born to viraemic mothers or via non-hospital delivery) — rather than reflecting a harmful effect of prophylaxis itself, and should not be interpreted causally.

### Univariable Associations with Confirmed HEI HIV Positivity: Continuous Exposures

Table 4 summarized univariable comparisons of continuous exposure variables between confirmed-positive and confirmed-negative infants. Maternal viral load (analyzed continuously) was more than fifteen-fold higher, on average, among mothers of positive infants than negative infants (mean 30,609 vs. 1,444 copies/mL; Mann–Whitney p < 0.001), consistent with the categorical finding above. Maternal ART duration before delivery was substantially shorter among mothers of positive infants (median 18.2 vs. 42.4 months; p < 0.001). EID turnaround time was more than twice as long, on average, for infants ultimately confirmed positive (mean 38.9 vs. 20.2 days; median 30 vs. 14 days; p < 0.001) — a pattern that may reflect additional confirmatory or repeat testing among infants with an initial reactive or equivocal result, prolonging their overall time to a final, confirmed result. Maternal age was modestly but significantly lower among mothers of positive infants (median 30 vs. 30 years; mean 29.75 vs. 31.03; p = 0.003). Estimated gestational age at maternal diagnosis was modestly earlier among mothers of positive infants (median 24 vs. 26 weeks; p = 0.019). Infant age at diagnosis was modestly younger among positive infants (median 8 vs. 11 months; p = 0.037).

**Table 4.** Univariable associations between continuous exposures and confirmed HEI HIV positivity (Mann–Whitney U test)

| **Exposure** | **Positive: median (IQR)** | **Negative: median (IQR)** | **Positive: mean** | **Negative: mean** | **p-value** |
|---|---|---|---|---|---|
| Maternal VL (copies/mL) | 40 (20–418) | 19 (0–25) | 30,609 | 1,444 | <0.001 |
| Maternal ART duration (months) | 18.2 (6.6–41.8) | 42.4 (20.9–68.1) | 26.1 | 46.7 | <0.001 |
| EID turnaround time (days) | 30 (12–30) | 14 (14–14) | 38.9 | 20.2 | <0.001 |
| Maternal age (years) | 30 (25–34) | 30 (26–35) | 29.8 | 31.0 | 0.003 |
| EGA at maternal diagnosis (weeks) | 24 (20.5–28) | 26 (22–31) | 23.9 | 26.5 | 0.019 |
| Infant age at diagnosis (months) | 8 (4–12) | 11 (2–18) | 9.2 | 11.3 | 0.037 |

*Note. IQR = interquartile range. Sample sizes for each comparison are reported in the main text; denominators vary across rows owing to differential field completeness in the source audit dataset.*

### Multivariable Logistic Regression

The strongest univariable associations were independent of one another. We fitted a multivariable logistic regression model including mHVL category, delivery site, and maternal ART status prior to pregnancy, restricted to the 812 infants with complete data on all three variables (66 positive, 746 negative) (Table 5). After mutual adjustment, mHVL>1,000 copies/mL remained the strongest independent predictor of confirmed positivity (adjusted odds ratio [aOR] = 9.95, 95% CI 4.27–23.17, p < 0.001), and non-hospital delivery remained independently associated with more than double the odds of positivity (aOR = 2.66, 95% CI 1.36–5.20, p = 0.004). Maternal ART status prior to pregnancy (newly diagnosed in pregnancy vs. known prior) was no longer statistically significant after adjustment (aOR = 1.47, 95% CI 0.75–2.88, p = 0.256), suggesting that its univariable association was substantially confounded by its correlation with mHVL and delivery site. The overall model was highly statistically significant (likelihood ratio χ2 = 30.78, df = 3, p < 0.001).

**Table 5.**
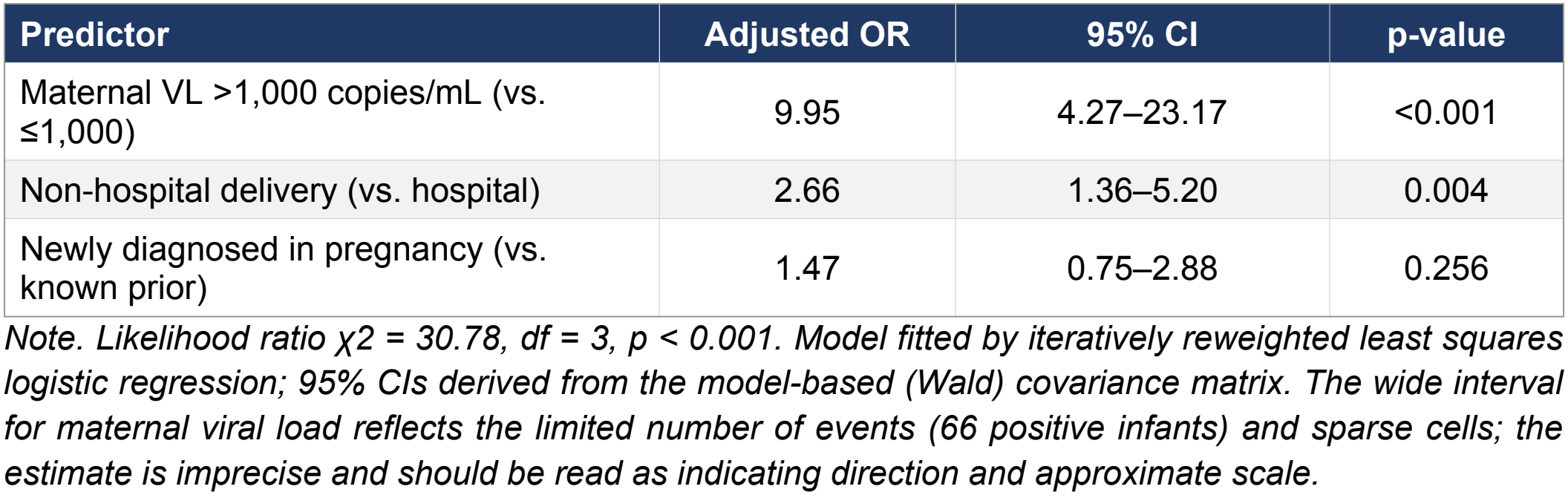
Multivariable logistic regression for confirmed HEI HIV positivity (n = 812; 66 positive)

### Robustness Check: Within-State Replication

The between-state ascertainment differences documented above, we tested whether the two strongest associations (mHVL, delivery site) replicated within Cross River State alone. The only state combining a substantial sample size (n = 112) with an intermediate, non-extreme positivity rate (47.3%), and therefore the state least likely to be distorted by case-audit enrichment or comprehensive-register near-zero ascertainment. Within Cross River State, delivery site remained a very strong and highly statistically significant predictor of positivity (hospital delivery 19.7% vs. non-hospital delivery 100.0%; χ2 = 59.72, p < 0.001, n = 108), closely mirroring the pooled, multi-state result. Sample size was insufficient within this single state to evaluate the maternal VL association (too few infants had both a recorded VL value and a determinate outcome). Maternal ART status prior to pregnancy showed a direction consistent with the pooled analysis (known prior to pregnancy 44.0% vs. newly diagnosed 62.5%) but did not reach statistical significance in this smaller subsample (χ2 = 0.41, p = 0.521). This within-state replication of the delivery-site association provides reassurance that this specific finding is unlikely to be solely an artefact of between-state case-ascertainment differences.

## Discussion

The study analyzed a multi-partner, multi-state Nigerian HEI/EID audit dataset identified mHVL before delivery and non-hospital delivery as the strongest, most robust, and mutually independent correlates of confirmed infant HIV positivity, with a more than fifteen-fold difference in mean mHVL and a more than two-fold difference in delivery-site-associated risk observed even after multivariable adjustment. A markedly shorter maternal ART duration before delivery and a longer EID turnaround time were also strongly associated with positivity. Equally important to these substantive findings, however, is a methodological one: this dataset’s structure — a stark, biologically implausible bimodal split in positivity between states, consistent with differential case-ascertainment by contributing partners — required an explicit case-control analytic reframing that we believe strengthens, rather than undermines, the validity of the associations reported here, while precluding any population-level transmission-rate interpretation of the pooled data, a methodological contribution we consider as important as the substantive clinical findings themselves.

### Maternal HIV Viral Load: The Dominant, Mechanistically Expected Predictor

The mHVL association was strong (aOR = 9.95 after adjustment) but imprecise (95% CI 4.27–23.17), reflecting the small number of events in the adjusted model; its direction and approximate scale are nonetheless consistent with the mechanistic and epidemiological literature. A 2025 systematic review and meta-analysis of maternal viral load and vertical HIV transmission found perinatal transmission risk below 0.2% when maternal viral load was suppressed below 50 copies/mL, with zero transmissions observed among women who both began ART before pregnancy and maintained viral suppression near birth [7]. Even at higher, but still guideline-defined “suppressed” thresholds, residual risk has been documented: a case-control study nested in the French Perinatal Cohort found that viral load remained independently associated with transmission even below 500 copies/mL, after adjustment for CD4+ count and ART duration [8], and a Zimbabwean nested case-control study found each log10 increase in antenatal viral load associated with a 29% increase in transmission odds [9].

### Delivery Site: A Robust, Modifiable Structural Determinant

Non-hospital delivery’s strong, independent association with confirmed positivity (aOR = 2.66), and its striking replication within Cross River State alone (19.7% vs. 100.0% positivity, p < 0.001), together identify delivery site as this analysis’s most actionable structural finding. This result is consistent with Nigeria’s own national data: NACA has reported that only 49% of Nigerian deliveries occur within a health institution nationally, falling to just 34% in rural areas, and has explicitly identified inconsistent antenatal and delivery-facility attendance as a central threat to the country’s EMTCT agenda [12]. It is also consistent with the broader international evidence that facility-based, risk-adapted delivery (including elective caesarean section where clinically indicated) reduces vertical transmission risk after adjustment for viral load and ART use [14]. Mechanistically, non-hospital delivery plausibly elevates transmission risk both directly (absence of skilled birth attendance, intrapartum antiretroviral dosing, and clean delivery practices) and indirectly, by correlating with reduced antenatal care engagement, delayed HIV diagnosis, and consequently shorter maternal ART duration — a pathway partially reflected in this analysis’s own finding that shorter ART duration was independently associated with higher positivity.

### Nigeria-Specific Context: Consistency with Prior National Findings

This analysis’s substantive findings align closely with two prior Nigerian studies conducted in geographically overlapping or comparable settings. A retrospective study of 1,651 mother-infant pairs across two North-East Nigerian facilities — within the same broad catchment (Adamawa State) sampled in the present dataset — found an overall MTCT rate of 9.7%, with the lowest transmission observed when both mother and infant received antiretroviral treatment or prophylaxis, and documented a substantial decline in transmission (from 14.3% to 4.9%) as PMTCT protocols strengthened between 2008 and 2014 [13]. Further, a larger nine-state Nigerian study of 2,405 HEIs followed for 18–24 months found that rural maternal residence, lack of maternal ART or prophylaxis, and low infant birth weight were independently associated with a positive final outcome [3] — findings that parallel this analysis’s delivery-site, ART-duration, and prophylaxis-pattern results, despite the different specific dataset, states, and years involved. Together with the present findings, this convergence across three independently conducted Nigerian analyses, spanning different states, time periods, and data sources, provides reasonably triangulated evidence that maternal viral non-suppression, delayed or absent ART, and non-facility delivery are the dominant, generalizable correlates of residual vertical HIV transmission in the Nigerian PMTCT programme context.

### The Prophylaxis Paradox: Confounding by Indication, Not Causal Harm

The counter-intuitive finding that infants receiving dual/combination antiretroviral prophylaxis showed higher crude positivity (64.49%) than those with no recorded prophylaxis (38.36%) or nevirapine monotherapy (3.85%) warrants careful interpretation. Infant antiretroviral prophylaxis is not randomly assigned in routine PMTCT practice. WHO recommendations, as adopted in the Nigerian national ART guidelines [5,6], provide that infants born to mothers with detectable viraemia, unknown viral suppression status, or other elevated-risk features receive intensified (dual or extended) prophylaxis, while lower-risk infants (born to durably suppressed mothers) typically receive single-drug prophylaxis or, per some protocols, none. This treatment-assignment pattern constitutes textbook confounding by indication: sicker or higher-risk infants are preferentially selected to receive the more intensive intervention, generating a spurious positive association between the intervention and the very outcome it is designed to prevent, when analyzed without adjustment for underlying risk. We therefore present this finding not as evidence that dual prophylaxis increases transmission risk — a conclusion contradicted by the entire international evidence base on infant prophylaxis efficacy [15] — but as an illustration of the specific infants the programme’s clinicians correctly identified as higher-risk and treated accordingly. This finding, alongside the observation that the source dataset did not capture prophylaxis timing relative to the WHO-recommended 72-hour post-delivery window, underscores that prophylaxis-related fields in this audit dataset are better suited to describing programmatic risk-stratification practice than to estimating prophylaxis efficacy.

### EID Turnaround Time and Testing Pathway

The finding that confirmed-positive infants experienced longer EID turnaround time (median 30 vs. 14 days) most plausibly reflects the additional confirmatory or repeat testing that a reactive or ambiguous initial result triggers, rather than TAT itself influencing transmission risk (which is biologically implausible, given that TAT is a post-infection measurement artefact rather than a pre-infection exposure). This interpretation is reinforced by the testing-pathway finding: infants tested by DNA PCR only (without an initial rapid serology screen) showed higher positivity than those receiving both tests, suggesting that in this programme, single-pathway DNA PCR testing was more often triggered by specific clinical concern (e.g., symptomatic presentation) prompting direct virological testing, whereas the combined rapid-plus-PCR pathway more often reflected routine, protocol-driven testing of a broader, lower-risk infant population.

National guidelines require DNA PCR results to reach the clinic and caregiver within four weeks of specimen collection at the latest, with specimens from facilities lacking PCR capacity moved to testing laboratories through the National Integrated Sample Referral Network [5]. The overall median turnaround time of 14 days in this dataset is well within that standard, whereas the median of 30 days among confirmed-positive infants slightly exceeds it. Turnaround times in other sub-Saharan African EID programmes are often considerably longer: an analysis of Uganda’s EID programme reported a median of 38 days between sample collection and result availability at the health facility, with only 59% of caregivers receiving their infant’s result and longer turnaround time possibly associated with lower receipt of results [16], and a chart review from rural Zambia described how the need to transport specimens to central laboratories delays diagnosis and the initiation of antiretroviral therapy [17]. Delayed results postpone treatment for infected infants, whose early mortality is high, and prolong uncertainty for uninfected infants, so reducing turnaround time is a programme priority; nucleic acid testing at birth and point-of-care testing in hard-to-reach areas, both included in Nigeria’s 2020 guidelines, are intended to shorten the time to diagnosis [5,6]. The longer turnaround observed here among confirmed-positive infants is consistent with the guideline requirement that a positive virological result be confirmed on a second specimen.

### Recommendations

1. Strengthen viral load monitoring and the management of viraemia near delivery. Programmes should ensure that every pregnant woman living with HIV has a viral load result close to delivery (including through point-of-care testing where available), that mothers with a viral load above 1,000 copies/mL receive enhanced adherence support and regimen review as indicated, and that the delivery facility is alerted so that the infant is managed as high-risk.
2. Promote facility-based delivery for women living with HIV. This includes birth planning during antenatal care, linkage between community or traditional birth attendants and facilities, and tracking of mothers who deliver outside facilities so that their infants still receive prophylaxis and early testing.
3. Reduce EID turnaround time to the national standard. Results should return within four weeks of specimen collection through the National Integrated Sample Referral Network, electronic result return through linked laboratory and patient-record systems, and birth and point-of-care testing in hard-to-reach areas, with turnaround time monitored as a routine quality indicator.
4. Standardize HEI/EID records across partners. Registers should capture prophylaxis type and timing relative to the 72-hour window, maternal ART start date and viral load results, and the final outcome at 18 months, and should include all HIV-exposed infants, not only those identified as positive, so that valid denominators are available.
5. Establish population-representative HEI/EID surveillance. Routinely compiled partner data should be harmonised within the national data repository and laboratory information systems to generate valid national and sub-national transmission estimates.
6. Strengthen future analyses. Larger harmonized datasets should be analysed with clustered or multilevel models and penalised regression for sparse data, and should include additional predictors (maternal ART duration, turnaround time and testing pathway) in adjusted models.

### Study Limitations

This study has several limitations:

1. Differential case ascertainment across participating states, including case-enriched audit records, limits generalizability and precludes interpreting observed HIV positivity proportions as population-level mother-to-child transmission rates.
2. The retrospective design and incomplete documentation of key variables, particularly maternal viral load and ART duration, may have introduced selection bias and reduced statistical power.
3. Maternal ART status at conception and ART duration before delivery were indirectly estimated, potentially introducing exposure misclassification and measurement errors.
4. The absence of data on infant prophylaxis initiation within 72 hours of birth prevented assessment of this critical intervention, while prophylaxis-related associations may be affected by confounding by indication.
5. Small subgroup sizes and only 66 confirmed HIV-positive outcomes restricted multivariable modelling to three predictors, increasing the likelihood of residual confounding and imprecise effect estimates.
6. Failure to account for facility- and state-level clustering may have affected confidence interval precision.
7. Unmeasured factors, including maternal ART adherence, infant feeding practices, and socioeconomic characteristics, further limit causal interpretation.

Although findings were consistent with previous studies, external validation using larger, prospectively collected, standardized multicentre datasets is warranted.

## Conclusion

In this multi-partner, multi-state Nigerian HEI/EID audit dataset, elevated maternal viral load before delivery and non-hospital delivery emerged as the strongest, most consistent, and mutually independent correlates of confirmed HIV positivity among HIV-exposed infants, with findings that replicated within a single state’s catchment and that converge closely with prior Nigerian and international evidence on the determinants of vertical HIV transmission. A critical methodological finding — marked, biologically implausible differences in HEI positivity across states, consistent with differential case-ascertainment by contributing implementing partners — required this analysis to be explicitly reframed as a case-control-style comparison rather than a population-representative cohort study reframing that, we believe, both preserved the validity of the clinical associations reported and offers a transferable methodological lesson for other researchers working with routinely compiled, multi-partner programmatic HIV audit datasets in Nigeria and comparable settings. These findings collectively reinforce the centrality of third-trimester maternal viral load monitoring and facility-based delivery to Nigeria’s Elimination of Mother-to-Child Transmission agenda, and underscore the parallel need for standardized, population-representative HEI/EID surveillance systems capable of generating valid national and sub-national transmission estimates to guide programme investment.

## Declarations

### Ethical approval

This analysis used de-identified, aggregate programmatic audit data and is considered exempt from formal human-subjects ethical review (see Methods); administrative approval for secondary use of the data was obtained from the National AIDS, Viral Hepatitis and STIs Control Programme (NASCP).

### Data availability

The de-identified aggregate dataset analyzed in this study is available from the corresponding author on reasonable request, subject to the compiling implementing partners’ data-sharing approval.

### Author contributions

UKO: Conceptualization, data curation, formal analysis and writing; JFE & TNY: Validation, Writing – review & editing; BA, OE, BA, HI: Writing – review & editing.

## Acknowledgments

The authors acknowledge the implementing partners and health facility staff and management across the 17 states represented in this dataset, whose routine PMTCT/EID case-tracking and audit activities made this analysis possible.

